# Effects of hydrogen-rich water consumption on high-intensity running activity during official football match-play in male football players: protocol for an exploratory randomised, double-blind, placebo-controlled, parallel-group trial

**DOI:** 10.64898/2026.12.07.26369895

**Authors:** Michal Hruby, Karel Hulka, Ante Raďa, David Bernatik

## Abstract

**Introduction:** Fatigue developing during football match-play may reduce players’ ability to maintain high-intensity activity and contribute to acute neuromuscular and perceptual fatigue. Hydrogen-rich water (HRW) has been proposed as a potential strategy to attenuate exercise-induced fatigue, but its effects during competitive football match-play remain unclear. This study aims to determine whether hydrogen-rich water consumption affects the temporal pattern of high-intensity running activity during an official football match.

**Material and methods:** This exploratory, randomised, double-blind, placebo-controlled, parallel-group trial will recruit 36 male football players competing in the second and third Czech national leagues. Participants will be allocated 1:1 to hydrogen-rich water or placebo. The study is designed to estimate between-group differences in the temporal pattern of high-intensity running activity and the associated uncertainty, rather than to provide a definitive assessment of efficacy. Supplementation will begin 72 hours before an official football match and continue on match day. The primary outcome will be high-intensity distance (HID), defined as distance covered at speeds >14.4 km·h⁻¹ and quantified in consecutive 5-minute intervals throughout the match using a 10-Hz global positioning system. Secondary match-load outcomes will include total distance, PlayerLoad, top speed, heart rate responses and Edwards’ summated heart rate zones. Acute match-induced fatigue will also be assessed from pre- to post-match changes in repeated-sprint ability, countermovement jump performance and perceived lower-limb muscle soreness. The primary outcome will be analysed using a linear mixed-effects model including treatment group, time and their interaction as fixed effects, with participant included as a random intercept. The primary analysis will follow the intention-to-treat principle. **Ethics and dissemination:** The study was approved by the Institutional Research Ethics Committee of the Faculty of Physical Culture, Palacký University Olomouc (Approval No. 161/2026; December 1, 2026). All participants will provide written informed consent before participation. The findings will be disseminated through publication in a peer-reviewed scientific journal and presentation at relevant national and international scientific conferences. **Clinical trial registration:** ClinicalTrials.gov, NCT07855120; registered Oct 5, 2026, https://clinicaltrials.gov/study/NCT07855120.

## Introduction

Football is an intermittent team sport characterised by repeated high-intensity actions, including sprinting, accelerations, decelerations, and changes of direction, interspersed with periods of lower-intensity activity [1,2]. The accumulation of these demands during match-play can induce acute and transient fatigue, manifested by sensations of tiredness and weakness and a decline in physical performance [3–5]. Match-related fatigue is reflected in reduced high-intensity running capacity following the most demanding periods of play, shorter distances covered during the later stages of a match compared with earlier periods, and impaired post-match physical performance [6,7]. Transient fatigue may also negatively affect technical actions, including passing and shooting, and may therefore influence overall match performance [8].

The mechanisms underlying fatigue during football match-play are multifactorial. Performance decline has been associated with substantial muscle glycogen depletion, dehydration, and thermoregulatory strain [4,9]. Repeated high-intensity actions also place considerable demands on anaerobic energy provision and are accompanied by phosphocreatine depletion, disturbances in ion homeostasis, and the accumulation of metabolic by-products, including inorganic phosphate and hydrogen ions [10–12]. These physiological changes can impair skeletal muscle contractility and reduce the ability to repeatedly produce high-intensity efforts [10,12]. As repeated-sprint exercise continues, the relative contribution of aerobic metabolism increases, making mitochondrial oxidative metabolism increasingly important for maintaining repeated high-intensity performance [13,14].

Increased aerobic energy turnover is accompanied by the production of reactive oxygen and nitrogen species (ROS/RNS) [15]. Although physiological concentrations of ROS/RNS play an important role in cellular signalling and exercise-induced adaptation, excessive production during strenuous exercise may disturb redox homeostasis, impair skeletal muscle contractile function, and contribute to fatigue [15–17]. The high-intensity and intermittent nature of football, together with frequent eccentric muscle actions, may further increase exercise-induced oxidative and metabolic stress [2,4]. Consequently, interventions capable of modulating excessive oxidative stress while maintaining mitochondrial function have attracted interest as potential strategies for attenuating fatigue and preserving physical performance during demanding exercise.

Molecular hydrogen (H₂) has recently received attention as a potential ergogenic and recovery-supporting intervention because of its antioxidative, anti-inflammatory, and cytoprotective properties [18–20]. H₂ was initially proposed to selectively reduce highly reactive oxygen species, particularly hydroxyl radicals [19], but subsequent evidence suggests broader biological effects involving intracellular signalling, redox homeostasis, inflammatory pathways, and mitochondrial function [18,21]. Hydrogen-rich water (HRW) represents a practical and non-invasive method of H₂ administration and has therefore increasingly been investigated in exercise and sports settings [22,23].

Previous studies suggest that HRW may influence several physiological and perceptual responses relevant to exercise-induced fatigue. [24] reported improved ventilatory responses together with lower blood lactate concentrations and ratings of perceived exertion during incremental exercise following HRW ingestion. In resistance exercise, HRW consumption was associated with improved maintenance of muscle performance, attenuated blood lactate responses, and reduced delayed-onset muscle soreness [25]. More recently, [26] demonstrated that HRW supplementation promoted selected aspects of recovery following two strenuous training sessions performed on the same day in elite fin swimmers, including countermovement jump performance, muscle soreness, and creatine kinase responses. However, the available evidence is not entirely consistent. [27] found that acute pre-exercise HRW ingestion did not improve running performance at maximal aerobic speed in trained track and field runners, suggesting that the potential ergogenic effects of HRW may depend on the characteristics of the exercise task.

Of relevance to football, Botek et al. [25] investigated the effects of molecular hydrogen on repeated-sprint performance in professional football players and demonstrated an attenuation of the performance decrement during repeated sprints. These findings suggest that H₂ supplementation may be particularly beneficial during exercise characterised by repeated high-intensity efforts and progressive fatigue. However, repeated-sprint protocols performed under controlled conditions cannot fully reproduce the complex physiological, tactical, and contextual demands of competitive football [2,28]. Furthermore, the running demands of a football match fluctuate considerably over time, and transient reductions in high-intensity activity may occur following the most demanding passages of play and towards the end of each half [6,7]. Whether the favourable effects of molecular hydrogen observed during controlled repeated-sprint exercise translate into better maintenance of physical performance during an actual competitive football match remains unknown. A placebo comparator was selected to isolate the effect of dissolved molecular hydrogen while maintaining participant, investigator and outcome-assessor blinding.

Therefore, the primary aim of this exploratory randomised trial is to estimate the effect of hydrogen-rich water consumption on the temporal pattern of high-intensity running activity during official football match-play. Secondary aims are to estimate its effects on internal load and acute post-match changes in repeated-sprint ability, jump performance and perceived lower-limb muscle soreness. We hypothesise that HRW consumption will attenuate the decline in high-intensity running activity as the match progresses. The study will provide preliminary effect estimates and information on variability to support the design of subsequent adequately powered trials.

## Material and methods

### Study design

This protocol was developed in accordance with the Standard Protocol Items: Recommendations for Interventional Trials’ (SPIRIT) checklist [29] as appropriate (see S1 File). The study is designed as an exploratory, randomised, double-blind, placebo-controlled, parallel-group trial with a 1:1 allocation ratio. Its principal purpose is to estimate treatment effects and their uncertainty under competitive match conditions. Participants will be randomly allocated to receive either hydrogen-rich water (HRW) or placebo using block randomisation stratified by playing position. Allocation concealment and blinding will be maintained throughout data collection and the primary statistical analysis.

The study will combine laboratory assessments with field-based measurements conducted during four official 11-a-side football matches played on a natural-grass pitch. Following eligibility screening and provision of written informed consent, participants will undergo a medical examination, anthropometric assessment and laboratory testing to determine individual peak heart rate (HR_peak_). Participants will subsequently be randomised to the HRW or placebo group and familiarised with the testing procedures and the Catapult GPS monitoring system (Vector S7, 10 Hz; Catapult Sports, Melbourne, Australia).

The intervention period will begin 72 hours before the official match. On match day, participants will complete the readiness-to-play questionnaire and assessment of perceived lower-limb muscle soreness. Neuromuscular performance will be assessed following the pre-match warm-up and immediately after the match using the repeated-sprint ability (RSA) and countermovement jump (CMJ) tests. External and internal loads will be monitored continuously throughout the match. Participants will be instructed to maintain their habitual diet and training practices throughout the study period and to avoid initiating any new nutritional supplements or recovery interventions. Participants will be instructed to maintain their habitual hydration practices, except for the prescribed HRW or placebo supplementation.

The study design is summarised in Figure 1, and was developed according to the Standard Protocol Items: Recommendations for Interventional Trials’ (SPIRIT2025) checklist the schedule of enrolment, interventions and assessments is presented in figure 1 Recruitment is scheduled to begin in February 2027.

**Fig. 1.**
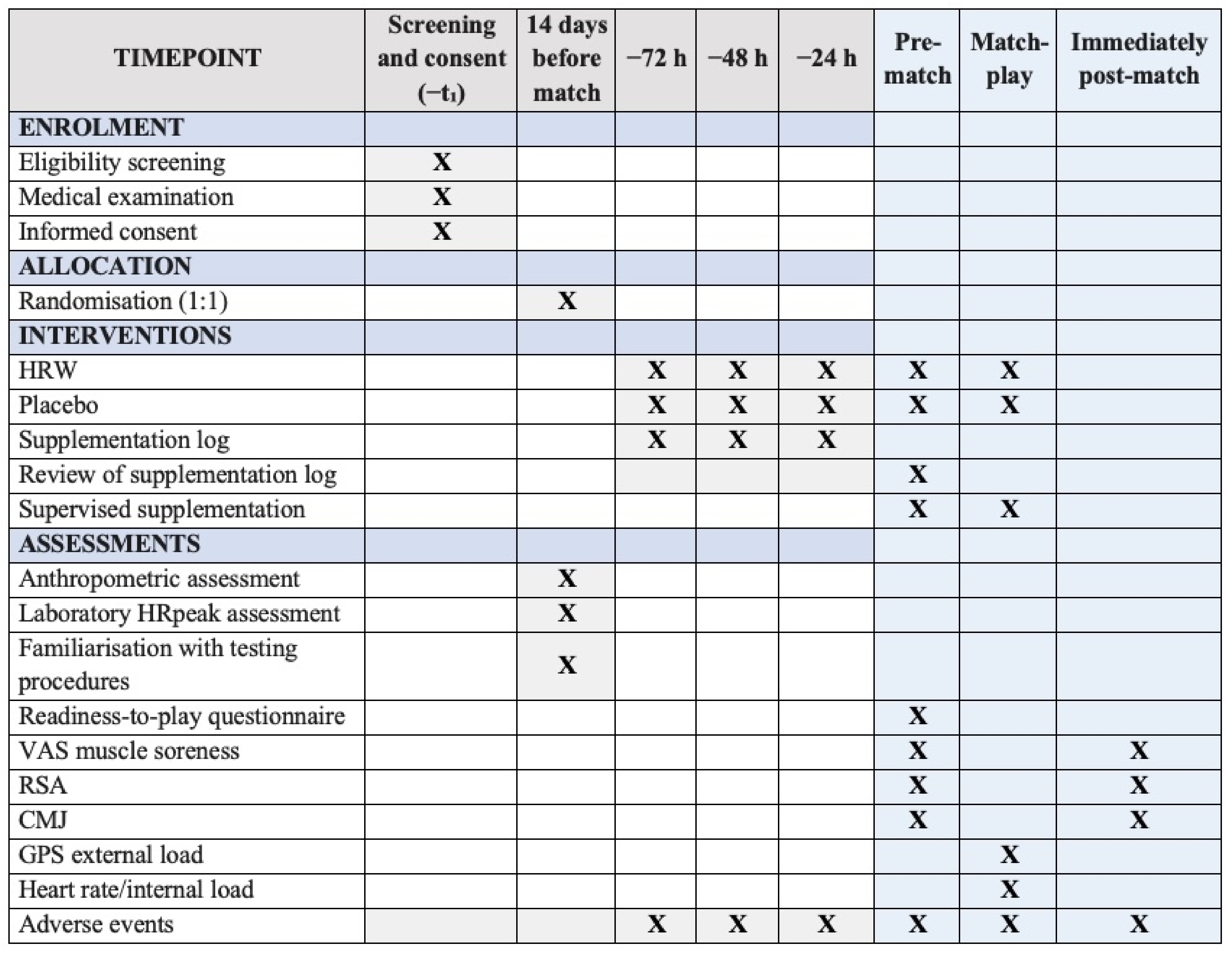
SPIRIT diagram. Schedule of enrolment, interventions and assessments according to SPIRIT 2025. HRW, hydrogen-rich water; HR_peak_, peak heart rate; VAS, visual analogue scale; RSA, repeated-sprint ability; CMJ, countermovement jump; GPS, global positioning system

**Fig. 2.**
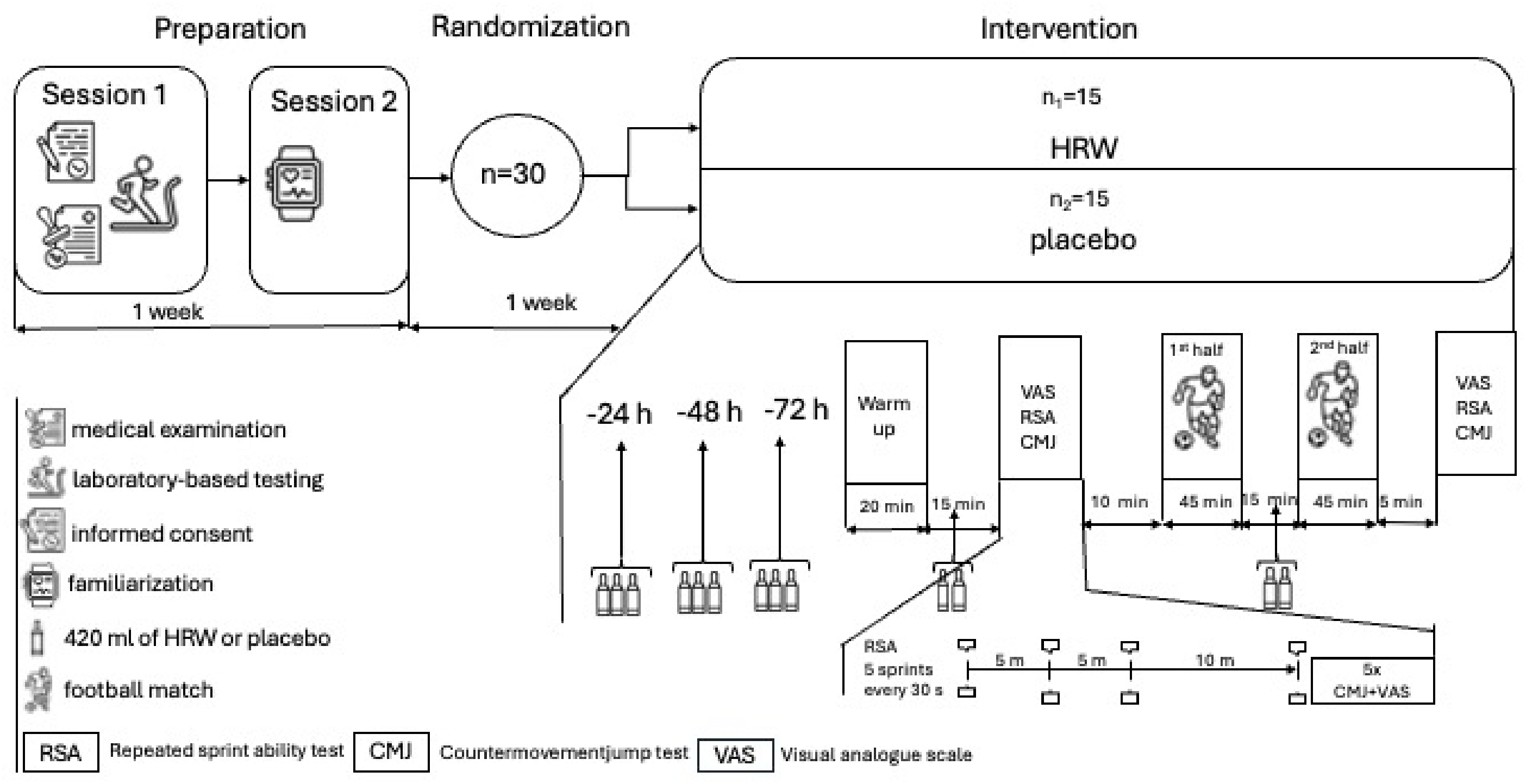
Description of study design

### Study population

#### Recruitment

An advertisement poster and an email invitation will be distributed to football clubs at second and third highest national competition in Czech Republic. This randomised, double-blind, placebo-controlled, parallel-group superiority trial will recruit 36 male football players competing in the second and third Czech national leagues. Recruitment materials, including an advertisement poster and email invitation, will be distributed to participating clubs, which will be encouraged to share them with potentially eligible players. Players interested in participating will undergo a two-stage screening process. Initial eligibility will be assessed by telephone using a standardised eligibility checklist. Potentially eligible players will subsequently be invited to the laboratory for a medical examination and baseline measures.

#### Eligibility criteria

Eligible participants will be male football players competing in the second or third tier of the Czech national football league system. Participants will be required to have at least 15 years of football experience and to participate in at least four team training sessions per week in addition to regular competitive matches. Players must be free from injury or other medical conditions that could limit their participation in training, testing or match-play. Players who have experienced an illness or injury during the three weeks preceding the baseline assessment will be excluded.

Players who complete less than 80 minutes of the official match will remain in the intention-to-treat population and will contribute all available data. Completion of at least 80 minutes of match-play will be required for inclusion in the supportive per-protocol analysis of match-load outcomes. Participating football clubs will be required to compete in the second or third tier of the Czech national football league system and to provide access to an official competitive match played on a natural-grass pitch. All laboratory and field assessments will be conducted by trained members of the research team with experience in the respective measurement procedures.

#### Sample size

A recruitment target of 36 participants, with approximately 18 allocated to each treatment group, was established on pragmatic grounds, considering the availability of eligible players and the logistical requirements of supplementation and pre-match, in-match and post-match assessments during four official competitive matches. Assuming approximately 15% attrition or incomplete outcome assessment, this target is expected to yield approximately 30 participants with complete assessments. All randomised participants will nevertheless be retained in their assigned groups for analysis, with available outcome data used as specified in the statistical analysis plan.

No formal power-based sample size calculation was performed. This study is intended to provide preliminary estimates of treatment effects and their uncertainty, rather than a definitive assessment of efficacy. The precision of these estimates will depend on between-player variability, within-player correlations across match intervals, and differences between matches. Although repeated measurements provide information on within-player trajectories, the 5-minute intervals do not represent independent participants.

Treatment-effect estimates will be reported with 95% confidence intervals. Given the limited sample size, these intervals may include both potentially meaningful benefits and no benefit or harm. Non-significant findings will therefore not be interpreted as demonstrating equivalence or the absence of an effect. Estimates of variability and within-player correlation will inform the planning of subsequent trials, alongside external evidence and a prespecified practically meaningful effect.

#### Patient and public involvement

Players and members of the public were not involved in the design, conduct, reporting, or dissemination plans of this study.

### Outcomes

#### Primary outcome

The primary outcome will be high-intensity distance (HID), defined as the distance covered at speeds >14.4 km·h⁻¹ and quantified in consecutive 5-minute intervals during match-play using a 10-Hz GPS system (Vector S7, Catapult Sports, Melbourne, Australia). The primary analysis will compare the temporal pattern of HID between the HRW and placebo groups using the treatment-by-time interaction in a linear mixed-effects model. Comparison of HID accumulated during the first and second halves will constitute a supportive analysis.

#### Secondary outcomes

Secondary match-performance outcomes will include total distance covered (TD), PlayerLoad, top speed (TS), and heart rate (HR) responses. External- and internal-load variables will be recorded continuously during the official match and evaluated in consecutive 5-minute intervals. Internal load will additionally be expressed using Edwards’ summated heart rate zones (SHRZ), based on the time spent in five intensity zones relative to individual HR_peak_. Acute post-match neuromuscular fatigue will be assessed as the change from pre-match to post-match performance in repeated sprint ability (RSA) and countermovement jump (CMJ) tests. Perceptual fatigue will be assessed using a 100-mm visual analogue scale (VAS) for lower-limb muscle soreness. Pre-to-post-match changes in these outcomes will be compared between the HRW and placebo groups.

### Interventions

#### Randomization process

Participants will be randomly allocated to either the hydrogen-rich water (HRW) group or the placebo group in a 1:1 ratio. Stratified block randomisation will be used to achieve balanced allocation according to playing position. Participants will be stratified into three predefined positional categories: defenders, midfielders, and forwards. Within each stratum, randomisation will be performed using fixed blocks of four participants, with two participants allocated to HRW and two to placebo within each completed block.

The random allocation sequence will be computer-generated by an independent researcher who will not be involved in participant recruitment, eligibility assessment, data collection, outcome assessment, or statistical analysis. The allocation sequence will be generated before participant enrolment and will remain inaccessible to investigators involved in recruitment and assessment.

Following confirmation of eligibility, provision of written informed consent, and completion of baseline assessments, participants will be enrolled by a member of the research team who will have no access to the randomisation sequence. Each enrolled participant will subsequently be assigned the next available allocation code within the appropriate playing-position stratum. The allocation code will determine whether the participant receives HRW or placebo.

HRW and placebo will be prepared and packaged by the manufacturer in visually identical 420-mL plastic-aluminium packs identified only by coded batch numbers. The correspondence between the allocation codes and intervention assignment will be held exclusively by the manufacturer and will not be disclosed to participants, coaches, investigators responsible for participant enrolment and data collection, outcome assessors, or the statistician until the database has been finalised and the primary statistical analysis has been completed. Thus, treatment allocation will remain concealed throughout enrolment, intervention administration, outcome assessment, and statistical analysis.

#### Blinding

A double-blind design will be implemented to minimize potential bias. The type of water (HRW or placebo) will be packaged identically with using distinct batch numbers. These batch numbers will be coded and maintained solely by the manufacturer, remaining undisclosed until after the completion of data collection and statistical analysis. Due to the colourless, odourless, and tasteless nature of molecular hydrogen (H₂), participants will be unable to differentiate between HRW and placebo. Both the players and their coaches, as well as the researchers responsible for data collection and outcome assessment, will be blinded to group allocation throughout the study. This procedure ensures allocation concealment and maintains the integrity of the blinding across all phases of the trial.

Treatment allocation may be unblinded before completion of the study only when knowledge of the assigned intervention is considered necessary for the medical management of a serious adverse event. In such circumstances, the principal investigator will contact the manufacturer holding the allocation code. The reason, date and circumstances of any premature unblinding will be documented.

#### Preparation of HRW and placebo

HRW will obtain in 420 mL plastic aluminium packs with a gas-tight cap (Aquastamina-R, Nutristamina, Ostrava, Czech Republic). Chemical characteristics of the HRW and placebo will be determined using the pH/ORP/Temperature-meter (AD14, Adwa Instruments, Szeged, Hungary). Concentration of the dissolved H_2_ will be determined using H_2_Blue reagent (H_2_ Sciences, Henderson, NV, USA) using the manufacturer’s guidelines. HRW/placebo characteristics will be as follows: pH=7.9/7.7, oxidation-reduction potential =−652/+170 mV, dissolved H_2_ concentration = 1.2-1.4/0.0 ppm. The placebo will be obtained from the HRW manufacturer and will be produce in a similar way as Aquastamina-R and packed in the same packs.

The participants will be instructed to consume three plastic aluminium packs (1260 mL) 72, 48, and 24 hours before official match, two plastic aluminium packs (840 mL) after finished pre-match warm up, one plastic aluminium pack (420 mL) during first half. A total of 5040 mL of water will be saturated.

#### Criteria for discontinuing or modifying the intervention

The allocated intervention will be discontinued at the participant’s request or if an adverse event occurs for which continued supplementation is considered medically inappropriate. No dose modification is planned. Participants who discontinue the intervention will remain in the trial and will be invited to complete outcome assessments unless they withdraw consent for further participation.

#### Intervention adherence

Participants will receive the required HRW or placebo packs for home consumption before the official match. They will be instructed to consume the assigned intervention according to the prescribed supplementation schedule and to record the date and time of each dose in an individual supplementation log. Consumption of the doses scheduled 72, 48, and 24 hours before the match will be self-administered and recorded by the participants. Participants will not be required to return empty packs.

Consumption of the intervention immediately before and during the official match will be supervised directly by the research team. Before the match, the supplementation log will be reviewed to verify adherence to the prescribed supplementation schedule. Protocol adherence will be defined as consumption of all prescribed doses of the allocated intervention according to the supplementation schedule. Participants who report missing one or more prescribed doses will be considered non-adherent to the intervention protocol.

### Data collection

#### Repeated sprint ability measurement

Participants will absolve 5×20 m sprint (approximately 3 s) departing every 20 s with active recovery (walk back to start). Two seconds before starting each sprint, the subjects will be asked to assume the start position. The electronic timing gates (Brower Timing Systems, Draper, UT, USA) will be set at the start line, after 5m, 10m, and finish line was at 20 m and always 0.70 m above surface. According to Pyne et al. (2008) recommendations Total time (TT) will be calculated as sum of 5 sprints.

#### Countermovement jump test (CMJ) and VAS scale

The countermovement jump (CMJ) test will be performed on a hardwood indoor surface, commonly used in sports science settings to ensure consistency and reliability of performance measurements. Participants performed five jumps and will be instructed to maximize jump height and minimize ground contact time. Participants start from the upright standing position with their hands on their hips. CMJ test will be performed on a mobile optical device OptoJump system (Microgate SRL, Italy). Participants perform three trials with 3 min recovery; best attempt will be used. The average jump height and reactive strength index (RSI) will be calculated. RSI will be calculated as jump time divided by contact time [31]. The self-reported perceptual measure by VAS will be applied to assess lower limb muscle pain [32]. VAS will be applied just after CMJ test on a horizontal 100mm length line with the left and right ends of the line corresponding to “no soreness during repeated maximal jumps” and “most soreness ever experienced during repeated maximal jumps”.

#### Heart rate and activity demands

Heart rate (HR) will be continuously recorded in 1s intervals during match using a Catapult GPS technology sampling at 10 Hz (Vector S7 4 GHz, Catapult Innovations, Melbourne, Australia), whereby subjects will have HR monitors affixed to their chest at the level of the xiphoid process. Heart rate responses will be presented relative to each subject’s individualized HR_max_ from laboratory measurement. Raw data from HR monitors will be exported into Microsoft Excel (v16.35; Microsoft Corporation; Redmond, WA, USA). To express training impulse Edwards SHRZ will be calculated as 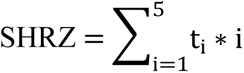, where *t_i_* is time spent in five heart rate zones: Zone 1 = 50-60 % of HR_max_, Zone 2 = 60-70 % of HR_max_, Zone 3 = 70-80 % of HR_max_, Zone 4= 80-90 % of HR_max_, Zone 5 = 90-100 % of HR_max_. To describe external load will be calculated total distance covered (TD), high intensity distance (HID; Kempton et al., 2014) as distance covered by speed >14.4 km·h^−1^, top speed (TS) and PlayerLoad as 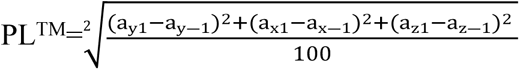, where *a_y_* was straight acceleration vector, *a_x_* is a side acceleration vector, and *a_z_* was vertical acceleration vector.

All measurements will be recorded and evaluated at 5 minute intervals to detect the development of transient fatigue during both halves of the official football match.

### Data management

Participant data will be recorded using unique study identification codes. Personally identifiable information will be stored separately from research data. Electronic study data will be stored on password-protected institutional servers at Palacký University Olomouc and will be accessible only to authorised members of the research team. Data will be checked for completeness and consistency before database lock and statistical analysis.

Following publication of the primary study findings, a de-identified dataset underlying the reported results will be deposited in Zenodo, subject to the conditions of participant consent and ethics approval. The dataset will be assigned a persistent digital object identifier (DOI) and accompanied by appropriate metadata to facilitate its interpretation and reuse.

Given the short duration, small sample size and low-risk nature of the intervention, no independent data monitoring committee will be established. The full study protocol and statistical analysis plan will be made publicly available as study documents accompanying the ClinicalTrials.gov record (NCT07855120; https://clinicaltrials.gov/study/NCT07855120) before completion of data collection and prior to database lock. Trial conduct, protocol adherence, completeness of data collection and documentation of adverse events will be monitored by the principal investigator throughout the study. No independent external monitoring is planned because this is a small, investigator-initiated trial involving a short-term, low-risk nutritional intervention.

### Statistical analyses

Analyses will prioritise estimation of treatment effects and their uncertainty. The primary treatment-by-time analysis and planned contrasts will be prespecified in the statistical analysis plan. Effect estimates will be reported with 95% confidence intervals, and p values will be interpreted as exploratory. Statistical analyses will be performed using IBM SPSS Statistics (IBM Corp., Armonk, NY, USA). Participant characteristics and study outcomes will be summarised using descriptive statistics. Continuous variables will be presented as mean and standard deviation (SD) or median and interquartile range (IQR), as appropriate, and categorical variables as frequencies and percentages. Baseline characteristics will be described by treatment group without formal significance testing. Adverse events will be summarised descriptively by treatment group.

The primary analysis will assess the effect of HRW on the temporal pattern of high-intensity distance (HID) during match-play. HID recorded in consecutive 5-minute intervals will be analysed using a linear mixed-effects model with treatment group (HRW vs placebo), time and the treatment-by-time interaction included as fixed effects and participant included as a random intercept. The treatment-by-time interaction will represent the primary test of whether the temporal pattern of HID differs between the HRW and placebo groups. Estimated marginal means with 95% confidence intervals (CIs) will be reported. As a supportive analysis, HID accumulated during the first and second halves will be analysed using an analogous mixed-effects model.

Secondary external- and internal-load outcomes, including total distance (TD), PlayerLoad, top speed (TS), heart rate (HR) and Edwards’ summated heart rate zones (SHRZ), will be analysed using analogous mixed-effects models, as appropriate to the structure of the respective outcome. Acute pre- to post-match changes in repeated-sprint ability, repeated countermovement jump performance and perceived lower-limb muscle soreness will be analysed using linear mixed-effects models including treatment group, time and the treatment-by-time interaction as fixed effects and participant as a random intercept.

Model assumptions will be assessed using residual diagnostics. Where substantial deviations from model assumptions are identified, appropriate transformations or alternative analytical approaches will be considered. For significant interaction effects, prespecified pairwise comparisons of estimated marginal means will be performed with adjustment for multiple comparisons. Effect estimates will be reported with 95% CIs and corresponding p values. Where hypothesis tests are performed, a two-sided significance level of 0.05 will be used. Interpretation will consider the magnitude, direction and precision of estimated effects rather than statistical significance alone. The primary analysis will follow the intention-to-treat principle and will include all randomised participants according to their allocated treatment group, using all available outcome data. Missing observations will not be replaced by single-value imputation. Linear mixed-effects models will be fitted using maximum-likelihood estimation, allowing participants with incomplete repeated measurements to contribute available data under the missing-at-random assumption. The extent and reasons for missing data will be reported by treatment group. If the amount or pattern of missing data is considered likely to affect interpretation of the primary outcome, sensitivity analyses will be performed using an appropriate multiple-imputation approach.

A supportive per-protocol analysis of the primary outcome will include participants who adhere to the prescribed supplementation protocol and complete at least 80 minutes of the official match. The per-protocol analysis will be interpreted as supportive and will not replace the primary intention-to-treat analysis.

No interim analyses are planned. As the study involves a short-term, low-risk nutritional intervention and a single match assessment, no formal statistical stopping rules are specified.

### Ethics and dissemination

Ethical approval for the study was obtained from the Ethics Committee of the Faculty of Physical Culture, Palacký University Olomouc (Approval No. 161/2026; December 1, 2026). The study will be conducted in accordance with the principles of the Declaration of Helsinki. Written informed consent will be obtained from all participants before enrolment and prior to any study-specific procedures.

Any substantial protocol amendments that may affect participant safety, the conduct of the study or the interpretation of its findings will be submitted to the Ethics Committee for approval before implementation. Relevant amendments will also be reflected in the ClinicalTrials.gov record (NCT07855120) and communicated to the research team and participants, where appropriate.

Participation will be voluntary, and participants may withdraw from the study at any time without providing a reason and without any consequences. Participant confidentiality will be protected throughout the study. Personal identifying information will be stored separately from coded research data, and access will be restricted to authorised members of the research team.

Adverse events will be monitored from the first administration of HRW or placebo until completion of the post-match assessments. Participants will be asked to report any adverse symptoms or health problems occurring during the intervention period. The nature, onset, duration and severity of any adverse event, together with its potential relationship to the intervention, will be documented. Any serious adverse event will be managed and reported in accordance with institutional and ethical requirements.

No specific post-trial care is planned because the intervention consists of short-term consumption of HRW or placebo and no long-term intervention-related risks are anticipated. Any health problem identified during the study will be managed according to standard medical procedures, and participants will be referred for appropriate medical care if required.

The study findings will be disseminated through publication in a peer-reviewed scientific journal and presentation at relevant scientific conferences. A summary of the main findings will also be provided to participating players and clubs. Authorship of resulting publications will be based on substantive contributions to the study and manuscript preparation.

### Study status and timeline

At the time of manuscript preparation, participant recruitment has not yet commenced. The current protocol is version 1.0, dated 5 October 2026. Recruitment is scheduled to begin in February 2027 and is expected to be completed by March 2027. Thirty-six male football players will be recruited, with data collection conducted across four official competitive matches. Each participant will undergo baseline assessments and familiarisation before receiving the allocated intervention, beginning 72 hours before their designated match.

Data collection is expected to be completed by May 2027. Data verification, database lock and the prespecified primary statistical analysis will be completed before treatment allocation is revealed to the investigators and statistician. Primary results are expected to be available by July 2027 and will be submitted for publication in a peer-reviewed journal (Fig. 3). De-identified data underlying the published findings and accompanying documentation will subsequently be deposited in Zenodo, in accordance with participant consent and ethics approval. Any changes to the planned timeline will be documented and reflected in the trial registry.

**Fig. 3.**
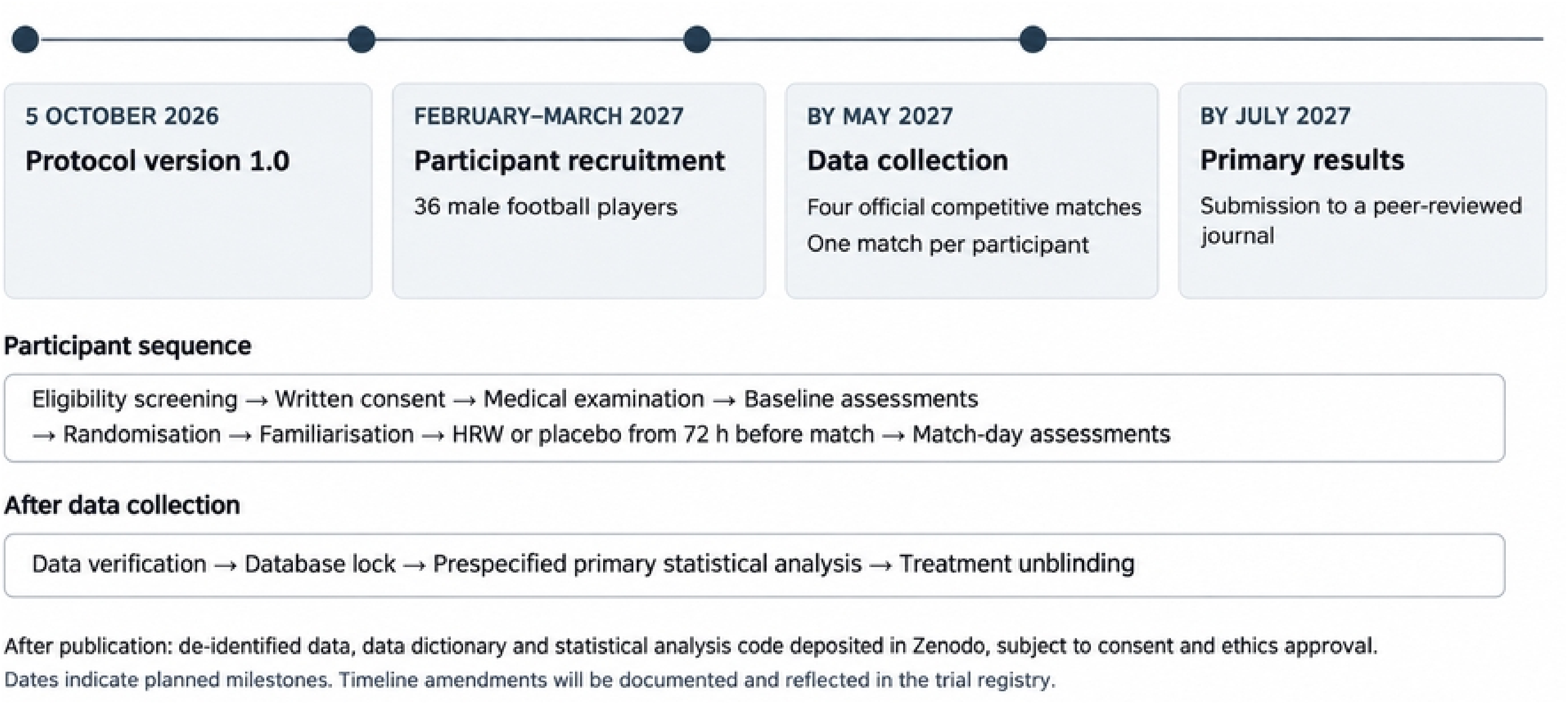
The timeline of the study

## Discussion

This exploratory trial will examine whether hydrogen-rich water supplementation influences the temporal pattern of high-intensity running activity during official football match-play. Previous research has examined molecular hydrogen supplementation across a range of exercise settings, but findings do not establish a consistent performance benefit across tasks [23]. For example, acute HRW ingestion did not improve running performance at maximal aerobic speed in trained runners [27]. The present study will extend this research by evaluating supplementation under competitive football conditions and estimating treatment effects alongside their uncertainty.

Conducting the study during official matches introduces operational constraints. Supplementation and testing must be coordinated with team routines, warm-up procedures and competition requirements. Administration during the first half will depend on opportunities permitted by match-play, while post-match testing may be affected by player availability and movement between assessment locations. Consistent implementation and documentation of actual supplementation and assessment times will therefore be important. Adherence to doses consumed at home will rely on participant logs, which cannot independently verify ingestion.

Interpretation of match running activity requires caution. Previous research has shown that fluctuations in high-intensity running may reflect pacing and situational influences as well as fatigue [6]. Accordingly, high-intensity distance will be interpreted as activity performed during competition rather than a direct measure of physiological capacity or fatigue. Lower running activity will not necessarily indicate greater fatigue, and higher activity will not by itself establish improved overall football performance. Pre- to post-match assessments of sprint and jump performance and muscle soreness will provide complementary outcomes, but the study will not assume that these measures represent interchangeable indicators of fatigue.

The pragmatic sample size and assessment across four matches will limit the precision and generalisability of treatment-effect estimates. Each participant will be observed during one match only, preventing estimation of their usual between-match variability. Repeated 5-minute observations will characterise within-match trajectories but will not constitute independent participants or eliminate uncertainty associated with the limited number of players and match contexts. Substitutions and incomplete assessments may further complicate interpretation, particularly when their occurrence is related to player performance or physical condition.

Treatment effects will therefore be interpreted primarily through their magnitude and 95% confidence intervals. Non-significant findings will not establish equivalence or exclude a practically meaningful effect, while statistically significant findings will require consideration of their precision and sporting relevance. Estimates of variability and within-player correlation will support the planning of subsequent trials, alongside external evidence and a prespecified practically meaningful effect.

Finally, because oxidative stress, inflammatory signalling and other proposed mediators will not be measured, any observed treatment effects cannot establish a specific biological mechanism of HRW action. The short supplementation period will also prevent conclusions about prolonged use. Inclusion of male players from the second and third Czech national leagues will limit extrapolation to female players, youth players and other competitive levels.

## Data availability

No datasets were generated or analysed for this study protocol. Following publication of the trial results, the de-identified participant-level data underlying the reported findings, together with a data dictionary and statistical analysis code, will be made publicly available in Zenodo and assigned a DOI. Data sharing will comply with participant consent, ethics approval and applicable data protection requirements. Any restrictions necessary to protect participant confidentiality will be disclosed, together with the procedure for requesting access to restricted data.

## Supporting information

**S1 Table.** Spirit 2025 checklist.

## Author contributions

Conceptualization: Michal Hruby, Karel Hulka, Ante Raďa

Data curation: Michal Hruby, David Bernatik

Formal analysis: Michal Hruby, Karel Hulka

Funding acquisition: Karel Hulka, Ante Raďa

Investigation: Karel Hulka, Ante Raďa, David Bernatik

Methodology: Michal Hruby, Karel Hulka, Ante Raďa

Project administration: Michal Hruby, David Bernatik

Resources: Michal Hruby, David Bernatik

Supervision: Karel Hulka, Ante Raďa

Validation: Karel Hulka, Ante Raďa

Visualization: Michal Hruby, Karel Hulka

Writing – original draft: Michal Hruby, Karel Hulka

Writing – review & editing: Michal Hruby, Karel Hulka, Ante Raďa

## Acknowledgements

The authors thank the participating football clubs for their cooperation in preparing the study.

